# Feasibility, Acceptability, and Safety of a Drug-Free Nasal Spray in Frontline Healthcare Workers During Respiratory Virus Season: A Randomized Pilot Study

**DOI:** 10.64898/2026.11.30.26369303

**Authors:** Mustafa Khan, Han N. Oo, Newton Le, Taiwo Ogundipe, Rishad Rahman, James N Luo, Ayesha Tariq, Orrin Devinsky, Jeffrey M Karp, Nitin Joshi, Vidya Menon

**Author notes:** **Corresponding author:** Correspondence: Vidya Menon, NYC Health and Hospitals/Lincoln, Bronx, NY, USA 10451.

## Abstract

**Background:** The nose is a key entry point for respiratory pathogens. Although vaccination, masking, and hand hygiene reduce this risk, their protection is incomplete, and individuals remain vulnerable despite these precautions, especially those with recurrent occupational exposure (e.g., healthcare workers). Pathogen Capture and Neutralizing Spray (PCANS) is a drug-free formulation designed for routine pre-exposure use. It coats the nasal lining to capture and neutralize airborne pathogens in the nose. PCANS has been commercialized as Profi Nasal Spray, a nasal hygiene product that cleanses the nasal passages of airborne contaminants. This exploratory study assessed the feasibility, acceptability, and safety of twice-daily Profi use among frontline healthcare workers over 8 weeks.

**Methods:** In this single-center, randomized, open-label study (ClinicalTrials.gov, NCT07887958), 127 frontline healthcare workers were randomly assigned 1:1 to the intervention group (n = 60; Profi spray twice daily for 8 weeks) or the control group (n = 67; no nasal spray for 8 weeks). All participants completed surveys every three days documenting respiratory symptoms, collected as a safety outcome, and exposure to patients with laboratory-confirmed COVID-19, influenza, or RSV. The Profi group also completed surveys on spray use and adverse events. Feasibility was measured by weighing returned bottles to estimate use, categorizing participants as full (>80% of expected usage), high (>50–80%), moderate (20–50%), or non-adherent (<20%, excluded from the per-protocol analysis); participants meeting the ≥20% threshold were included in the per-protocol analysis. Safety was assessed from adverse-event reports reviewed by a safety monitoring team, and acceptability through one-on-one interviews with 20 participants, selected to represent a range of adherence levels, side effects, and symptom experiences.

**Results:** Among the 60 Profi users, 51 (85%) met the minimum adherence threshold and 21 (35%) achieved full adherence. Participants found the spray easy to use. Local side effects were infrequent. There were no reported serious adverse events or discontinuations due to adverse events. Respiratory symptom outcomes, monitored for safety assessment, did not differ significantly between the per-protocol Profi group and controls. In an exploratory subgroup analysis of 73 participants reporting exposure to patients with confirmed COVID-19, influenza, or RSV, Profi users experienced a 67% lower rate of symptomatic episodes (IRR 0.33, 95% CI 0.11-0.99; p = 0.049) and 52% lower symptom-day burden (symptom-days per person-week; SDBR 0.48, 95% CI 0.28-0.81; p = 0.0083) than controls; the risk of reporting respiratory symptoms was 54% lower but not statistically significant (RR 0.46, 95% CI 0.16-1.30; p = 0.14). These exploratory findings were based on self-reported symptoms without laboratory confirmation of infection.

**Conclusions:** Twice-daily use of Profi was feasible, generally acceptable, and well tolerated among frontline healthcare workers over eight weeks. In exploratory analyses of participants reporting exposure to infected patients, symptomatic episodes and symptom-day burden trended lower with Profi use, although the study was not powered to evaluate efficacy. These hypothesis-generating findings, based on self-reported symptoms, support further investigation in a larger, placebo-controlled efficacy trial with laboratory-confirmed infection outcomes.

Trial registration: https://clinicaltrials.gov/study/NCT07887958. Registered [Oct 22,2026]. Retrospectively registered.

## Background

Respiratory infections are among the most common illnesses people experience [1, 2]. Seasonal respiratory viruses cause substantial morbidity, healthcare utilization, absenteeism, and economic loss every year, even outside of pandemic periods [3, 4]. Healthcare workers who routinely encounter patients with respiratory infections, face this occupational exposure daily. Further, the emergence of novel respiratory pathogens remains an ongoing global threat. Better tools to reduce the risk of respiratory infection could be valuable in preventing routine respiratory infections and in future epidemic and pandemic preparedness.

Vaccines, masking, and handwashing can reduce the rate and severity of infections, but all have limitations. Vaccines can be highly effective, but protection is often limited to specific pathogens- or strains, with variable immune responses and limited protection against other variants. Repeated updating is often required, as viruses such as influenza evolve. High-quality face masks can reduce the transmission of respiratory viruses but can be difficult for continuous and correct use, and are unacceptable for some people. Further, gaps and leakage around the mask edges can compromise filtration efficiency, allowing some inspired air to bypass the filter material[5]. Handwashing can prevent infections transmitted by contact but provide no protection against airborne spread. Thus, vaccines, masking, and handwashing cannot eliminate respiratory illnesses due to airborne pathogens.

The nasal mucosa plays a critical role as a portal for both acquisition and transmission of respiratory pathogens following exposure to contaminated airborne particles [6–8]. Nasal sprays and rinses are potential tools for respiratory protection. This approach utilizes chemical agents, such as antiseptics or small-molecule drugs including nitric oxide, to deactivate the pathogen in the nasal cavity, or a polymer acting as a physical barrier to prevent pathogen entry through the nasal lining [9, 10]. Nasal sprays containing nitric oxide [11], iota-carrageenan [12], or silver nanoparticles [13] reduced COVID-19 infection rates in randomized studies. However, these approaches have focused almost exclusively on influenza and COVID-19, often relying on a single mode of action [14], although the burden of respiratory illness extends well beyond these two pathogens.

Pathogen Capture and Neutralizing Spray (PCANS) is a drug-free formulation offering protection against diverse respiratory viruses and bacteria. PCANS acts via a three-step, multimodal approach. First, the spray enhances capture of pathogen-laden respiratory droplets from inspired air, before they reach the lower airways. Second, the spray creates a physical barrier over the nasal mucosa that limits invasion and colonization by pathogens. Lastly, the spray rapidly neutralizes diverse respiratory pathogens, including the common influenza virus, SARS-CoV-2, and *Streptococcus pneumoniae* [14]. In a mouse model of severe influenza (A/Puerto Rico/8/1934), a single, prophylactic nasal administration of PCANS reduced lung viral titers by >99.99%, suppressed lung inflammation, and resulted in 100% survival, compared with 0% in controls. PCANS also showed broad-spectrum *in vitro* neutralization of multiple respiratory viruses and bacteria. The formulation remained in the nasal cavity of mice for up to 8 hours, and no adverse events were observed following daily intranasal instillation for 14 days.

PCANS was commercialized as Profi Nasal Spray (Akita Biosciences), a cosmetic product intended to cleanse the nasal passages of airborne contaminants, as part of a drug-free personal hygiene routine. Profi is marketed as a cosmetic product without direct or implied claims regarding disease prevention or treatment or effects on the structure or function of the body. Its ingredients are listed in the FDA’s Inactive Ingredient Database or classified as Generally Recognized as Safe (GRAS), with a history of use in commercially available nasal and topical products [14]. However, this cannot substitute for a systematic clinical evaluation. We conducted a prospective, randomized, open-label exploratory study among frontline healthcare workers at a public hospital in New York City. The primary aim was to evaluate the feasibility, acceptability, and safety of twice-daily Profi Nasal Spray use over 8 weeks. Feasibility was assessed by the amount of spray used, estimated from the weight of the returned bottles; acceptability by one-on-one qualitative interviews; and safety by adverse-event monitoring, with respiratory symptoms monitored as an additional safety measure. Comparisons of respiratory symptoms between groups were exploratory and hypothesis-generating, and the study was not designed or powered to assess efficacy.

## Methods

### Trial design

This was a single-center, prospective, randomized, open-label (unblinded), mixed-methods exploratory study of frontline healthcare workers conducted at a New York City public hospital. The study was retrospectively registered at ClinicalTrials.gov (NCT07887958). The study protocol was approved by the Biomedical Research Alliance of New York (BRANY) Institutional Review Board before enrollment began. The prespecified objectives were to evaluate (1) feasibility of twice-daily nasal spray use over 8 weeks, (2) safety by assessing adverse events in the intervention and control groups, and (3) acceptability, based on semi-structured one-on-one interviews exploring participant experiences with the spray. Respiratory symptoms were prospectively monitored as an additional safety measure; comparisons between groups were exploratory and hypothesis-generating, and the study was not designed or powered to establish efficacy.

### Participant selection

Frontline healthcare workers were enrolled from February 1 to 15, 2025, for an 8-week prospective study conducted during a period of high community activity of influenza, respiratory syncytial virus (RSV), and COVID-19 [15]. Consenting healthcare workers were screened for eligibility and asked about receipt of influenza, COVID-19, and RSV vaccines before enrollment. The health system required influenza vaccination for healthcare workers. Exclusion criteria included an upper respiratory infection or diagnosis of COVID-19, RSV, or influenza within 7 days before enrolment; a history of nasal disorders, allergic rhinitis, asthma, chronic obstructive pulmonary disease, or other ear, nose, and throat disorders; daily use of another nasal spray; nasal mucosal erosion, ulceration, or septal perforation; autoimmune disease; a history of hypersensitivity, allergy, or anaphylactic reactions; pregnancy, breastfeeding, or attempting to become pregnant; and use of medications that could affect nasal symptoms or respiratory infection, including nasal decongestants or immunosuppressants. The target sample size of 67 participants per arm was chosen to estimate the proportion of participants meeting the minimum adherence threshold for inclusion in the per-protocol analysis (≥20% of expected spray usage) with a 95% confidence interval half-width of approximately ±9%, allowing for an anticipated 10% attrition rate. No formal power calculation was performed, as the study was not designed to test an efficacy hypothesis.

### Intervention, control, and randomization

Participants were randomized 1:1 to the intervention or control group using a computer-generated fixed allocation sequence generated by a blinded biostatistician not involved in participant contact. Participants assigned to the intervention group were instructed to use the Profi nasal spray twice daily for 8 weeks. Unblinded research staff demonstrated the appropriate administration technique. The control group did not receive a nasal spray. The study design is summarized in Figure 1A.

**Figure 1.**
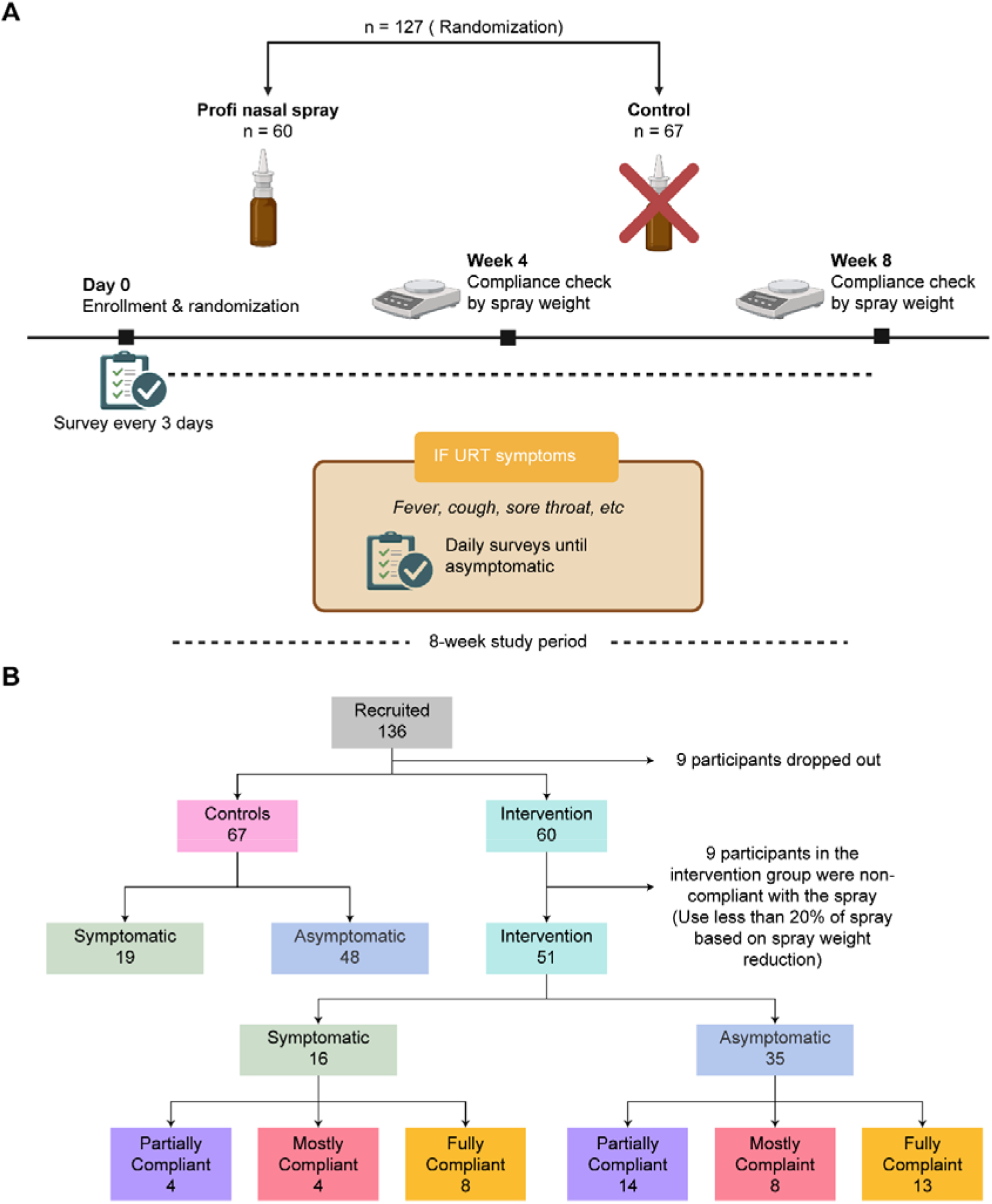
Study design and participant flow. **(A)** Frontline healthcare workers were randomized 1:1 to the Profi nasal spray (n = 60) or control (n = 67) and surveyed every 3 days for 8 weeks; spray adherence was assessed by bottle weight at weeks 4 and 8, and participants with upper respiratory tract symptoms completed daily surveys until symptom resolution. **(B)** Of 136 participants recruited, 9 withdrew before randomization (67 control, 60 intervention). Nine intervention participants were non-adherent (<20% of expected spray usage) and excluded from the per-protocol analysis. Among the 51 remaining, 16 were symptomatic (4 moderate, 4 high, 8 full adherence) and 35 asymptomatic (14 moderate, 8 high, 13 full adherence); controls: 19 symptomatic, 48 asymptomatic.

### Nasal Spray Application and Monitoring

Participants were provided with Profi nasal spray and educated on its use and storage by the research team. At study onset, participants received one bottle, containing a four week supply. After four weeks, participants had an in-person visit to return the first bottle, have its remaining weight recorded, and receive the second bottle. After eight weeks, participants had a second in-person visit to return the second bottle and have its remaining weight recorded. Adherence was assessed based on spray usage, expressed as a percentage of the expected spray usage estimated from the bottle weight had the spray been used as instructed (twice daily). Participants were categorized as having full adherence if the observed usage was >80% of expected, high adherence if >50% to 80%, moderate adherence if 20% to 50%, and non-adherence if <20% of expected. Participants with at least 20% of the expected usage were considered to have met the minimum adherence threshold (≥20% of expected spray usage) and were included in the per-protocol analysis. All participants were reminded about handwashing and advised to follow institutional recommendations for masking and use of personal protective equipment.

### Questionnaire Assessment

All participants were requested to complete “Questionnaire I” (Supplementary File) every 3 days until the end of the study at 8 weeks. The questionnaire asked whether participants had used the spray twice in the last 24 hours (yes/no), whether the spray was easy to use, whether the scent was acceptable, whether it stung or burned, and whether participants experienced any other adverse reaction following use, such as new nasal discomfort, nasal irritation, changes in smell or taste, or nosebleeds (epistaxis). Participants were also asked whether, over the last 3 days, they had been in contact with a patient with a confirmed diagnosis of COVID-19, influenza, or RSV, and whether, over the last 24 hours, they had had fever (temperature >37.5°C) or symptoms of upper respiratory tract infection. If the participant reported an adverse event, exposure to a patient with a confirmed diagnosis of COVID-19, influenza, or RSV, or any new symptoms of fever or respiratory tract infection in the last 24 hours, then they were directed to complete the RiiQ™ (Respiratory Infection Intensity and Impact Questionnaire)[16, 17]. They were instructed to take the survey every day until symptom resolution. The RiiQ™ is a patient-reported outcome measure developed to assess respiratory infections, including RSV, influenza, and other acute respiratory infections[16, 17]. The symptom scales cover six upper respiratory symptoms (e.g., sore throat) and lower respiratory symptoms (e.g., shortness of breath), and seven systemic symptoms (e.g., fever, headache, fatigue). Each item refers to the past 24 hours and is rated on a scale from 0 (none) to 3 (severe), with higher scores indicating more severe symptoms. Each scale score is calculated by summing the responses and dividing by the number of items in the scale; scales therefore range from 0 (no symptoms) to 3 (highest symptom intensity). The questionnaires were administered via SurveyMonkey. A license to use the RiiQ™ was obtained from Measured Solutions for Health Pty Ltd. Definitions of key study terms, including exposure, adverse events, symptomatic status, episodes, duration, survey completion, and spray adherence categories, are provided in Table S1.

### Participant retention and withdrawal

Participants could withdraw from the study at any time, with or without providing a reason. If nasal spray use was interrupted, as reported on the every-3-day questionnaire, and not resumed within 72 hours, the intervention was considered discontinued; the participant discontinued the intervention but remained in study follow-up and was followed for adverse events until 30 days after the last dose. Visits completed after the protocol-defined window but before the next window opened were classified as late; visits not completed before the next window opened were classified as missed, and study staff attempted to reschedule missed visits as soon as possible. Participants who did not complete the final in-person 8-week visit and could not be contacted were considered lost to follow-up; study staff documented at least three telephone attempts on separate days to contact these participants before this classification was applied.

### Qualitative assessment of participant experience

Semi-structured one-on-one interviews were used to elicit in-depth, first-person accounts of participants’ experiences during use of the study spray. Participants for this qualitative part of the study were purposively selected from the study cohort using a stratified sampling approach to ensure representation across key subgroups, including level of adherence (adherent vs. non-adherent), occurrence of adverse events, and respiratory symptom status (asymptomatic vs. symptomatic). Interviews were conducted using a semi-structured interview guide developed to address six core domains: (1) ease of use, (2) adherence and routine, (3) perceived effectiveness, (4) acceptability and satisfaction, (5) barriers to and facilitators of use, and (6) overall experience and suggestions for improvement. Open-ended questions and follow-up probes allowed participants to elaborate on their experiences in their own words while ensuring consistent coverage of topics across interviews. All interviews were audio-recorded with participant consent. Recordings were subsequently transcribed verbatim to produce written transcripts for analysis.

### Feasibility evaluation

Feasibility was evaluated as the proportion of participants in the intervention group who met the minimum adherence threshold for per-protocol inclusion, defined as achieving at least 20% of the expected spray usage over the 8-week study period; participants meeting the threshold include all participants in the moderate, high, and full adherence categories (see below). Spray weights were used to estimate the proportion of expected spray use and to categorize adherence: participants with a usage of <20% of expected were considered non-adherent and excluded from the per-protocol analysis, and participants with a usage of 20-50%, >50-80%, and >80% of expected were categorized as moderate, high, and fully adherent, respectively (Table S1). This 80% threshold for full adherence was used previously to define adherence in nasal spray clinical trials [18] and with the conventional "good adherence" benchmark [19, 20]. Applying an 80% threshold in this study would have excluded 39 of the 60 intervention participants, leaving too few for the planned exploratory comparisons; the more permissive 20% minimum threshold was therefore prespecified to preserve the sample available for these analyses. This choice is conservative for the between-group symptom comparisons; including participants with lower total use dilutes, rather than inflates, any observed difference, whereas a strict 80% cutoff would have retained only the 21 highest users and risked overestimating benefit in this exploratory setting. Because adherence was measured as cumulative usage over the 8-week period, these categories reflect total spray use and do not distinguish daily dosing patterns (e.g., consistent once-daily use from intermittent use).

### Safety evaluation

Safety was assessed through adverse-event reporting on Questionnaire I, administered every 3 days (see Questionnaire Assessment). The safety population included all randomized intervention participants who used at least one dose of study spray (n = 60); adverse events were monitored in both groups (n = 127). Safety was assessed through adverse-event reporting on Questionnaire I, administered every 3 days. For mild or moderate adverse events that were not life-threatening and were considered unrelated to respiratory infection, the study team assessed the event and followed the participant closely to evaluate progression and severity. If a serious adverse event (classified according to NHLBI Adverse Event and Unanticipated Problem Reporting criteria) occurred, the study intervention was paused or discontinued as appropriate. A data monitoring team oversaw regularly reviewed safety data and made recommendations based on ongoing assessments.

Respiratory symptom occurrence, frequency, duration, and burden were monitored throughout the study to assess the potential for the nasal spray use to cause new or worsening respiratory symptoms by comparing these measures between the intervention and control groups. Exposure and symptom data were collected via the every-3-day questionnaire described under Questionnaire Assessment. Participants reporting an adverse event, a relevant exposure, fever, or new respiratory symptoms were directed to complete a more detailed questionnaire, the Respiratory Infection Intensity and Impact Questionnaire (RiiQ™), which they continued to complete daily until symptom resolution. Participants who developed symptoms of an upper respiratory infection, including fever, rhinorrhea, sore throat, cough, and/or body aches, were encouraged to undergo testing for COVID-19, influenza, and RSV at the hospital using PCR or antigen testing in accordance with hospital protocol. Intervention participants were encouraged to continue nasal spray use during respiratory symptoms unless otherwise directed for safety reasons. Study personnel contacted symptomatic participants daily until symptom resolution to assess spray use and administer the symptom questionnaire, allowing characterization of symptom intensity and duration. This monitoring was designed as a safety assessment. Comparisons of respiratory symptom occurrence, frequency, duration, and burden between groups were conducted in the per-protocol population (67 control, 51 intervention participants who met the minimum adherence threshold), were exploratory, hypothesis-generating, and not intended, nor was the study powered to establish efficacy.

### Acceptability evaluation

Acceptability was assessed through the semi-structured qualitative one-on-one interviews described under Qualitative Assessment of Participant Experience to elicit in-depth, first-person accounts of participants’ experiences with use of the spray. Audio-recorded interviews were transcribed verbatim, and transcribed interviews were imported into NVivo qualitative data analysis software for coding and thematic analysis. Two trained research assistants, blinded to participant identity and study group assignment, independently coded the transcripts to minimize bias and enhance the credibility of the findings. Coders met to compare coding decisions, resolve discrepancies through discussion and consensus, and refine the codebook iteratively. Thematic analysis was used to identify recurring patterns and themes within and across the predefined domains of ease of use, adherence, perceived effectiveness, acceptability, and barriers/facilitators to use.

### Statistical analysis

Patient data were collected via Survey Monkey, and de-identified data was exported from SurveyMonkey into an Excel database. Baseline demographics and clinical characteritsics for each group were not collected. After the end of the study, the data were coded, and analyzed using R statistical software (R Core Team, 2024). All participants were included in the analysis regardless of the number of surveys completed. Surveys were scheduled every 3 days; missed surveys were treated as missing and were not imputed. Each participant contributed all available survey responses to the analysis. Exploratory analysis compared the number and duration of symptoms, including risk ratio (RR) and odds ratio (OR) of being symptomatic: the RR compares the probability of having symptoms between the two groups, and the OR estimates the odds of having symptoms in the intervention group compared with the control group. In addition, symptom-day burden and the incidence rate of symptomatic episodes were compared between the two groups. Symptom-day burden was defined as the ratio of symptom-days to person-weeks in each study arm; symptom-days were calculated as the sum of the duration, in days, of all reported symptomatic episodes for each participant, and person-weeks were calculated as the cumulative time, in weeks, that each participant was observed and at risk during the study period, consistent with the person-time denominator approach used in other community-based respiratory illness surveillance studies [21, 22]. The incidence rate of symptomatic episodes was defined as the ratio of symptom episodes to person-weeks in each study arm, and the incidence rate ratio (IRR) compared this rate between the intervention and control groups. The analogous group-to-group ratio for symptom-day burden was calculated the same way (intervention-group burden divided by control-group burden) but is reported as a burden ratio rather than an IRR, since symptom-days reflect cumulative duration rather than a count of discrete incident events. Median symptom durations were compared between the control and intervention groups and assessed by Wilcoxon rank-sum test.

Exploratory analysis assessed lower respiratory tract (LRT), upper respiratory tract (URT), and systemic symptom scores, defined as the median responses to the RiiQ corresponding to each respective domain, due to non-normal distribution of the scores in each domain. In addition, Kaplan–Meier analysis was conducted to assess the time needed to return to usual health, defined as resolution of an illness episode.

An exploratory subgroup analysis was performed among participants reporting exposure to patients with confirmed COVID-19, influenza, or RSV during the study period. Because exposure status and spray adherence were determined after randomization, these subgroup comparisons may have been affected by selection bias and should not be interpreted as preserving the balance established by randomization. Given the exploratory nature of the respiratory symptom analyses and the multiple outcomes examined, no adjustments were made for multiple comparisons. Reported p-values are nominal, and the findings are hypothesis-generating, not confirmatory evidence of efficacy.

## Results

### Participants

We recruited 136 frontline healthcare workers between February 1 and 15, 2025. Nine participants withdrew prior to randomization for personal reasons; 127 were randomized: 67 controls and 60 in the intervention group (Figure 1A, Figure 1B). More than 80% of participants were physicians, and all had received influenza vaccination per health-system requirements.

A further nine intervention participants were excluded from the per-protocol analysis as they had less than 20% of the expected spray usage at weeks 4 and 8, indicating non-adherence, resulting in a final per-protocol analysis population of 67 control participants and 51 intervention participants (Figure 1B; Table 1). All symptom comparisons between groups were performed in this per-protocol population; safety analyses included all randomized intervention participants who used <u>at least one spray</u> dose (n = 60); the feasibility outcome was assessed among all 60 randomized intervention participants. Because intervention participants were selected into the per-protocol population based on post-randomization adherence, these comparisons do not retain the randomization balance and are exploratory. During follow-up, 19 of 67 controls (28%) and 16 of 51 intervention participants (31%) reported respiratory symptoms.

**Table 1:** Summary of feasibility,and safety symptom outcomes.

| **Outcome** | **Control (n = 67)** | **Intervention (n = 60)<sup>1</sup>** |
|---|---|---|
| **Feasibility (adherence)<sup>2</sup>** |  |  |
| Met minimum adherence threshold (≥20% of expected spray usage), n/N (%) | - | 51/60 (85) |
| Full adherence (>80%), n (%) | - | 21 (35) |
| High adherence (>50-80%), n (%) | - | 12 (20) |
| Moderate adherence (20-50%), n (%) | - | 18 (30) |
| Non-adherent (<20%), n (%) | - | 9 (15) |
| **Safety (8 weeks)** |  |  |
| Serious adverse events, n | - | 0 |
| Epistaxis, n | - | 0 |
| New nasal discomfort/irritation or smell/taste change, % of surveys<sup>3</sup> | - | 16/2086 (0.8) |
| New nasal stinging or burning, % of surveys<sup>3</sup> | - | 40/2,086 (1.9) |

**Footnotes**
<sup>1</sup> 60 recruited participants were randomized into the intervention group.
<sup>2</sup> Adherence was assessed by bottle weight at weeks 4 and 8, as a percentage of the expected spray usage. Participants meeting the minimum adherence threshold (≥20% of expected reduction) were included in the per-protocol analysis; categories are moderate (20–50%), high (>50–80%), and full (>80%) adherence. Non-adherent participants (<20%) were excluded from the per-protocol analysis.
<sup>3</sup> Proportion of all surveys completed by the 60 intervention participants in which the event was reported; both <3% of survey responses.

### Twice-daily use of the nasal spray was feasible among frontline healthcare workers

To determine whether twice-daily use of the drug-free nasal spray was feasible for frontline healthcare workers, we assessed adherence by measuring the amount of spray remaining in each participant’s bottle at weeks 4 and 8. Using this approach, 51 of the 60 intervention participants (85%) met the minimum adherence threshold (≥20% of expected spray usage), 21/60 (35%) had full adherence, 12/60 (20%) had high adherence, and 18/60 (30%) had moderate adherence; the remaining 9 (15%) were non-adherent and excluded from the per-protocol analysis (Figure 1B; Figure 2A, B). Adherence levels were distributed similarly among symptomatic and asymptomatic intervention participants. Among the 16 symptomatic intervention participants, 4 (25%) had moderate adherence, 4 (25%) had high adherence, and 8 (50%) had full adherence. Among the 35 asymptomatic intervention participants, 14 (40%) had moderate adherence, 8 (23%) had high adherence, and 13 (37%) had full adherence (Figure 1B). These findings support the feasibility of twice-daily use of the Profi drug-free nasal spray among frontline healthcare workers over the 8-week study period.

**Figure 2.**
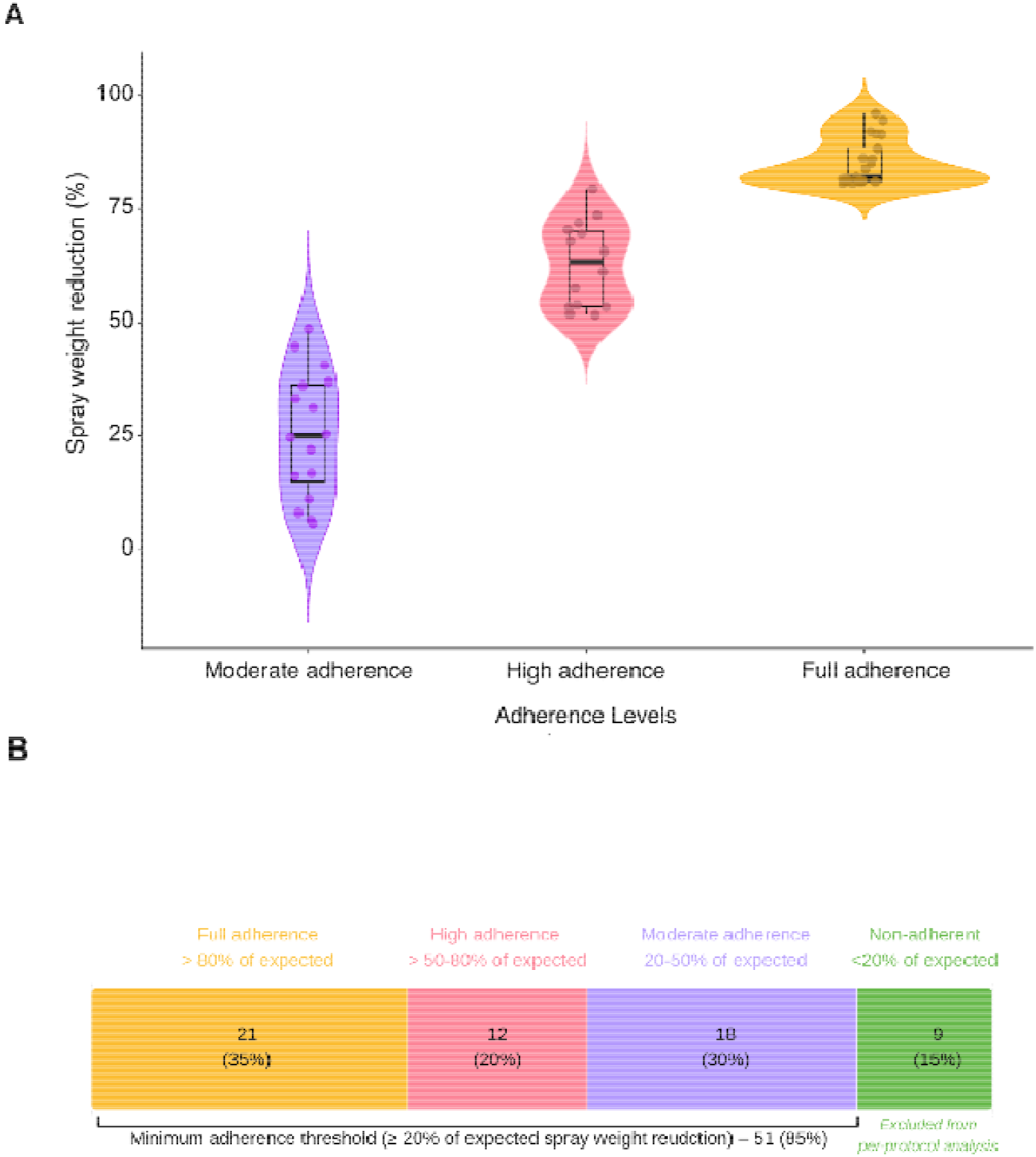
Spray use among the 60 intervention participants. **(A)** Spray usage by adherence category (moderate, 20–50%; high, >50–80%; full, >80% of the expected amount). **(B)** Participants per category; 51 (85%) met the minimum adherence threshold (≥20% of expected spray usage) and were included in the per-protocol analysis.

### The nasal spray was generally well accepted

To further explore acceptability, we performed qualitative one-on-one interviews with 20 participants purposively selected, using the stratified sampling approach described above, to represent different levels of spray adherence, adverse event occurrence, and respiratory symptom status. All participants described the spray as straightforward to use and not requiring assistance. One participant noted: "It was easy to use. I didn’t need any help. The application was straightforward with no issues." However, some participants expressed uncertainty about maintaining use beyond the study period. As one participant explained: "I usually don’t take things long term. I used it for as long as the study required. Maybe six to eight weeks. I’m not sure about long term use." Forgetfulness emerged as a key barrier to adherence, particularly with the twice-daily dosing schedule. One participant stated: "It was not because of side effects or discomfort – I just forgot." One participant from the group that met the minimum adherence threshold expressed a preference for the nasal spray over medicated alternatives, describing it as "certainly less irritating… better than Afrin." Some participants identified product characteristics that negatively influenced their experience; for example, one participant described difficulty controlling the amount of liquid delivered, noting: "I think at first I was pressing too aggressively. When I pressed too fast, more [water] came out and it got messier." Participants generally did not identify major safety concerns associated with use of the nasal spray, though local sensations following administration, particularly burning or tingling, were identified as factors that influenced perceptions of tolerability. One participant noted: "if [the spray] didn’t have that tingling or burning sensation during the first few uses, that would have helped." Several participants also described not experiencing illness or respiratory symptoms while using the spray, despite exposure to potential sources of infection through clinical work and during allergy and influenza season: "It was flu season, and I wasn’t sick that time. I work in the hospital, so I was exposed. I didn’t get sick during that period." Another participant similarly noted, "I don’t know if it prevented symptoms, but I didn’t experience any." These are participants’ subjective impressions and are not intended to represent evidence of efficacy. Overall, these qualitative findings indicate that participants in the intervention arm found use of the nasal spray easy to use and acceptable.

### The nasal spray demonstrated a favourable safety profile

No serious adverse events were reported in the intervention cohort (n = 60) during the 8-week study (Figure 3A; Table 1). No nosebleeds (epistaxis) were reported among the 60 intervention participants (as-treated population) during the study. New nasal discomfort, nasal irritation, and/or changes in smell or taste were reported by four participants with moderate adherence, one with high adherence, and two with full adherence (Figure 3A). These events were infrequent across repeated surveys, with six of the seven affected participants reporting them in <10% of their survey responses and one participant with full adherence reporting them in ∼20% of responses (Figure S1). New nasal stinging or burning was reported by four participants with moderate adherence, four with high adherence, and seven with full adherence (Figure 3A); the proportion of surveys with a positive response generally remained below 20% among participants with moderate adherence, below 10% among those with full adherence, and below 20% among those with high adherence, with the exception of one participant with high adherence who reported stinging or burning in ∼75% of surveys (Figure S1). Importantly, local symptoms were uncommon across the 2,086 surveys completed by the 60 intervention participants: nasal discomfort, irritation, and/or changes in smell or taste were reported in 16 surveys (0.8%) and nasal stinging or burning in 40 surveys (1.9%) (Figure 3B).

**Figure 3.**
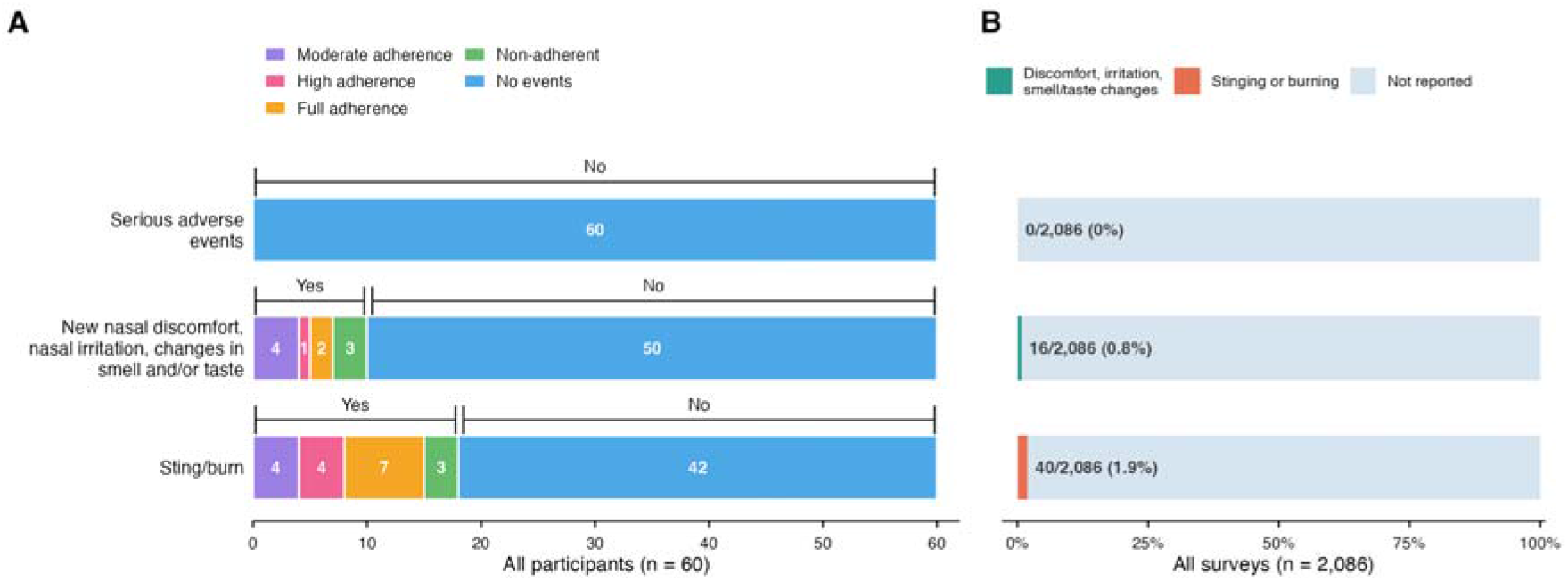
Local tolerability. **(A)** Intervention participants reporting each event at least once, by adherence category (n = 60). **(B)** Percentage of all 2,086 completed surveys with each event reported. No serious adverse events were reported.

Among the nine non-adherent intervention participants, no SAEs were reported. Three reported new nasal discomfort, irritation, or changes in smell or taste while using the spray, in 5%, 7%, and 9% of their surveys, respectively. Three others reported stinging or burning in 5%, 14%, and 17% of their surveys (Figure S1). In summary, no serious adverse events or episodes of epistaxis were reported, and the local sensations described above were transient and infrequent at the survey level. These findings indicate that the nasal spray was generally well tolerated during the 8-week study period.

### Respiratory symptoms trended numerically lower in the intervention group

Having assessed the feasibility, acceptability, and safety of the nasal spray, we next examined the respiratory symptom data collected as part of this safety monitoring. As noted in Methods, this comparison was exploratory and not powered or intended to establish efficacy. Nasal congestion was the most frequently reported respiratory symptom in both groups; in the intervention group, the next most frequently reported symptoms were fatigue and sore throat, while in the control group they were cough and expectoration (Table S2).

During the 8-week study period, the 19 symptomatic control participants experienced 27 symptom episodes, compared with 19 episodes among 16 symptomatic intervention participants who met the minimum adherence threshold (Figure 4A). None of the symptomatic participants from the intervention and control groups underwent testing for COVID-19, influenza, and RSV. The median number of symptom episodes per symptomatic participant was 2 in the control group and 1 in the intervention group (p = 0.14) (Figure 4B).

**Figure 4.**
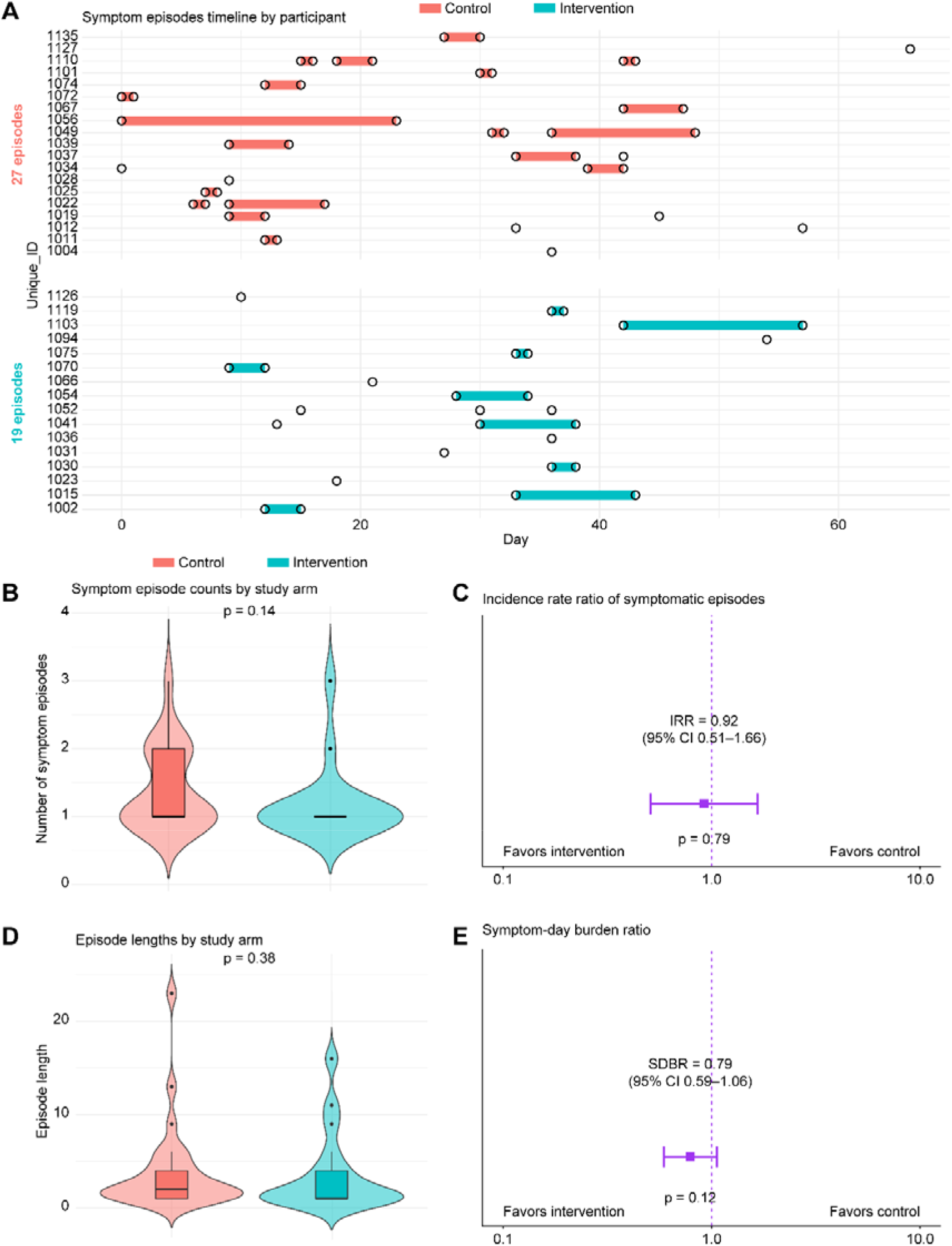
Respiratory symptom episodes. **(A)** Timing and duration of symptom episodes per participant over the 8-week study period (control, 27 episodes; intervention, 19 episodes); points denote single-day episodes. **(B)** Symptom episode counts per participant (medians compared using the Wilcoxon rank-sum test). **(C)** Incidence rate ratio of symptomatic episodes, calculated as episodes per person-week in the intervention group relative to controls. **(D)** Episode duration (medians compared using the Wilcoxon rank-sum test). **(E)** Symptom-day burden ratio, calculated as symptom-days per person-week in the intervention group relative to controls. In C and E, squares show point estimates and lines show 95% CIs.

Across all participants, the 67 controls experienced 27 symptom episodes over 536 person-weeks, corresponding to 0.0504 episodes per person-week. The 51 intervention participants who met the minimum adherence threshold experienced 19 symptom episodes over 408 person-weeks, corresponding to 0.0466 episodes per person-week. The incidence rate ratio (IRR) of symptomatic episodes was 0.92 (95% CI, 0.51–1.66; p = 0.79) (Figure 4C; Table 2).

**Table 2:**
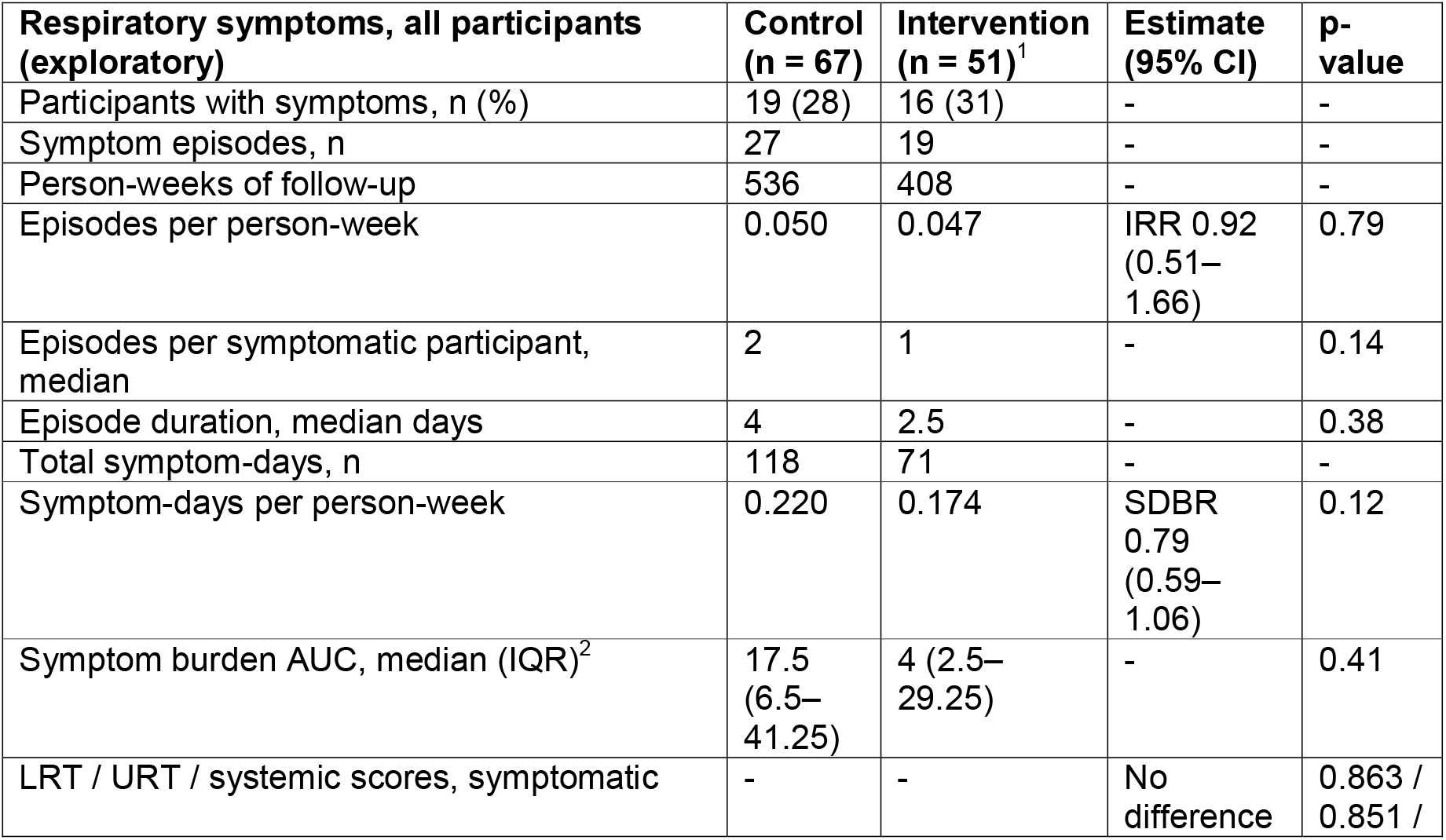
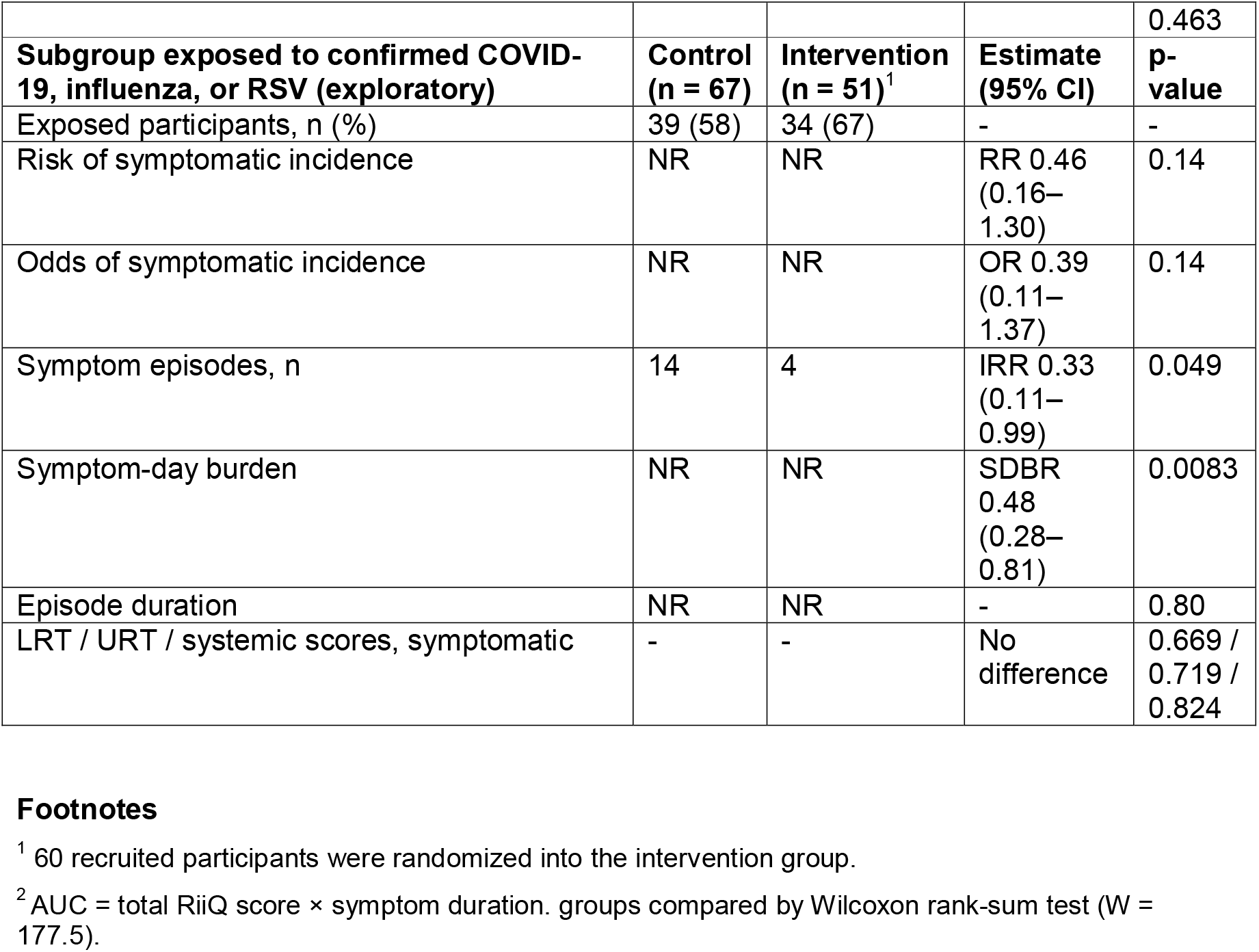
Summary of exploratory respiratory symptom outcomes.

| **Respiratory symptoms, all participants (exploratory)** | **Control (n = 67)** | **Intervention (n = 51)**<sup>1</sup> | **Estimate (95% CI)** | **p-value** |
|---|---|---|---|---|
| Participants with symptoms, n (%) | 19 (28) | 16 (31) | - | - |
| Symptom episodes, n | 27 | 19 | - | - |
| Person-weeks of follow-up | 536 | 408 | - | - |
| Episodes per person-week | 0.050 | 0.047 | IRR 0.92 (0.51–1.66) | 0.79 |
| Episodes per symptomatic participant, median | 2 | 1 | - | 0.14 |
| Episode duration, median days | 4 | 2.5 | - | 0.38 |
| Total symptom-days, n | 118 | 71 | - | - |
| Symptom-days per person-week | 0.220 | 0.174 | SDBR 0.79 (0.59–1.06) | 0.12 |
| Symptom burden AUC, median (IQR)<sup>2</sup> | 17.5 (6.5–41.25) | 4 (2.5–29.25) | - | 0.41 |
| LRT / URT / systemic scores, symptomatic | - | - | No difference | 0.863 / 0.851 / 0.463 |
| **Subgroup exposed to confirmed COVID-19, influenza, or RSV (exploratory)** | **Control (n = 67)** | **Intervention (n = 51)**<sup>1</sup> | **Estimate (95% CI)** | **p-value** |
| Exposed participants, n (%) | 39 (58) | 34 (67) | - | - |
| Risk of symptomatic incidence | NR | NR | RR 0.46 (0.16–1.30) | 0.14 |
| Odds of symptomatic incidence | NR | NR | OR 0.39 (0.11–1.37) | 0.14 |
| Symptom episodes, n | 14 | 4 | IRR 0.33 (0.11–0.99) | 0.049 |
| Symptom-day burden | NR | NR | SDBR 0.48 (0.28–0.81) | 0.0083 |
| Episode duration | NR | NR | - | 0.80 |
| LRT / URT / systemic scores, symptomatic | - | - | No difference | 0.669 / 0.719 / 0.824 |

**Footnotes**
<sup>1</sup> 60 recruited participants were randomized into the intervention group.
<sup>2</sup> AUC = total RiiQ score × symptom duration. groups compared by Wilcoxon rank-sum test (W = 177.5).

Median symptom-episode duration was 4 days in the symptomatic control group and 2.5 days in the symptomatic intervention group that met the minimum adherence threshold (p = 0.38) (Figure 4D).

The control group experienced 118 total symptom-days over 536 person-weeks of follow-up, corresponding to 0.220 symptom-days per person-week. The intervention group that met the minimum adherence threshold experienced 71 total symptom-days over 408 person-weeks, corresponding to 0.174 symptom-days per person-week. The symptom-day burden ratio was 0.79 (95% CI, 0.59–1.06; p = 0.12) (Figure 4E; Table 2).

Median symptom burden, measured as the area under the curve (AUC; total RiiQ score × symptom duration), was 17.5 (IQR, 6.5–41.25) in the control group and 4 (IQR, 2.5–29.25) in the intervention group that met the minimum adherence threshold. The between-group difference was not statistically significant (Wilcoxon rank-sum W = 177.5, p = 0.41) (Figure 5). In the time-to-recovery analysis, the Kaplan–Meier curves separated early, with a shorter observed time to return to usual health among symptomatic intervention participants and converged by approximately day 10 (Figure 6); this analysis was exploratory. Median LRT, URT, and systemic symptom scores did not differ significantly between groups among symptomatic participants (LRT p = 0.863; URT p = 0.851; systemic p = 0.463; Figure S2).

**Figure 5.**
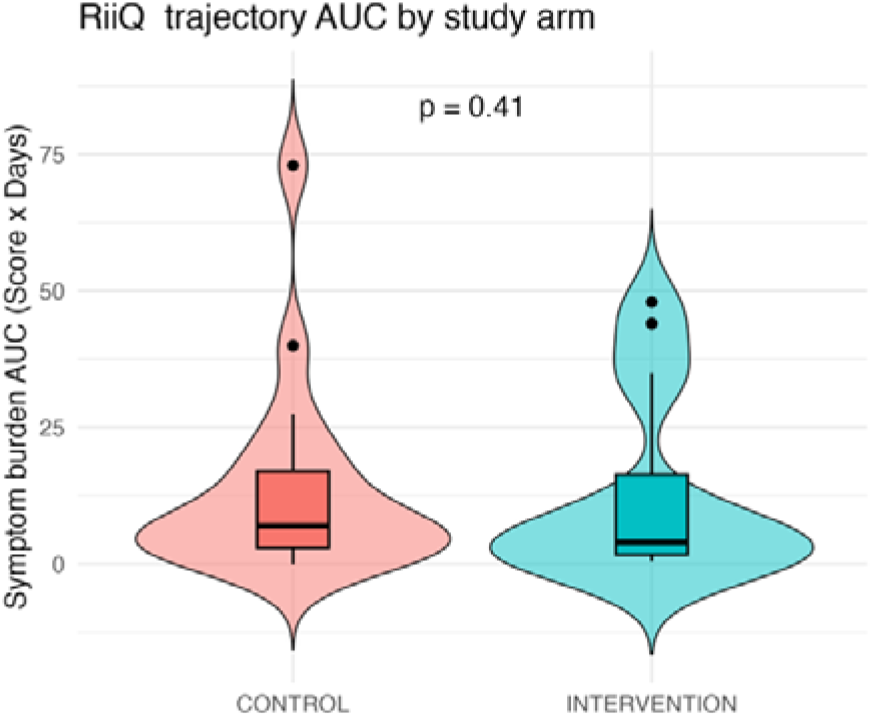
Symptom burden per episode. Total symptom burden, calculated as the area under the curve of the daily Respiratory Infection Intensity Questionnaire (RiiQ) score by symptom duration (score × days), among symptomatic participants. Groups compared using the Wilcoxon rank-sum test (W = 177.5, p = 0.41).

**Figure 6.**
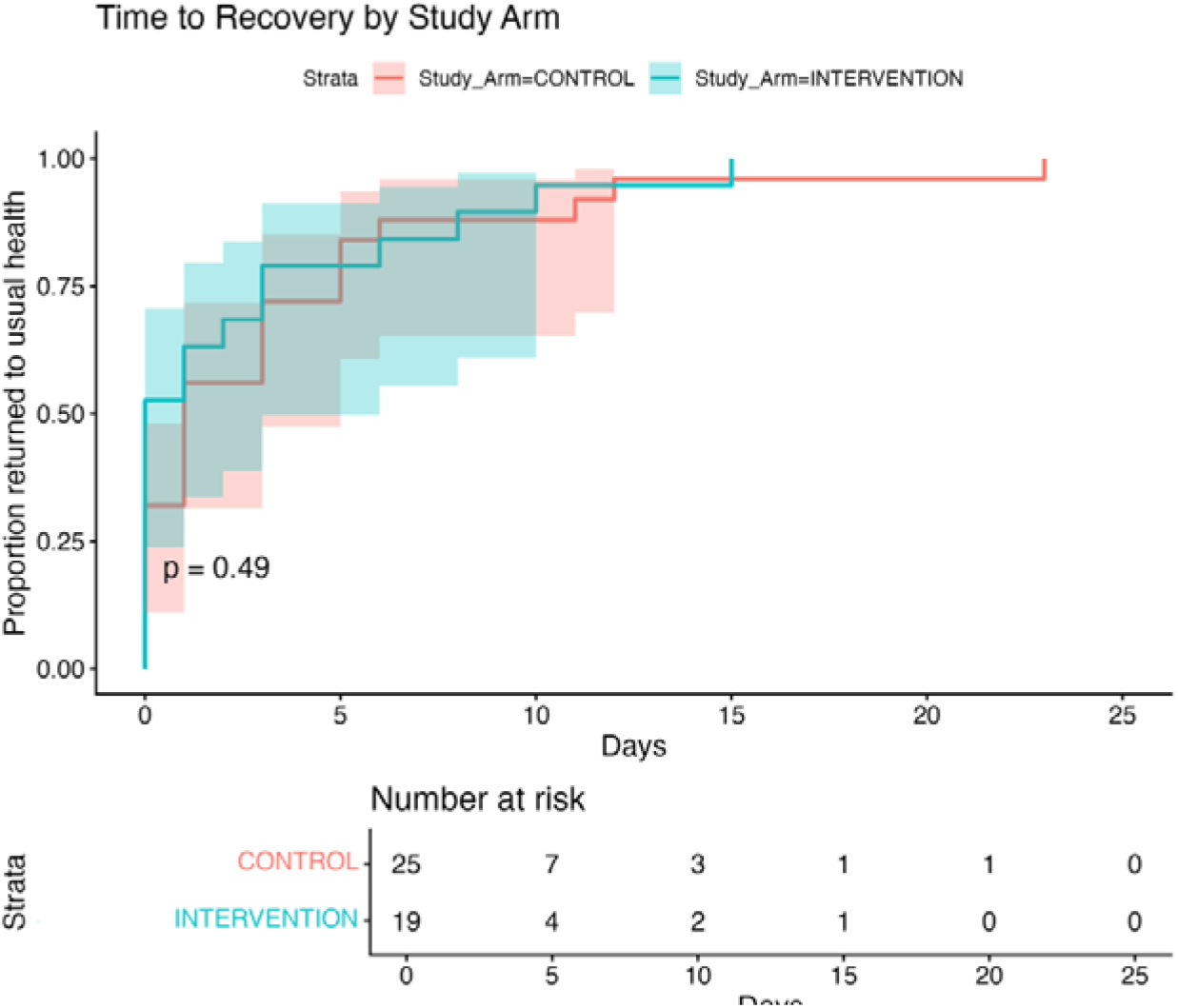
Time to return to usual health. Kaplan–Meier curves for resolution of symptomatic episodes (return to usual health) in the control (25 episodes) and intervention (19 episodes) groups; shaded bands show 95% CIs and the table shows the number at risk. Curves compared using the log-rank test; this analysis was exploratory.

Overall, respiratory symptom incidence and burden trended numerically lower in the intervention group across several measures, including symptom-day burden, episode duration, and symptom burden, though none of these differences were statistically significant, consistent with a study that was not powered to detect a modest effect. Taken together, these exploratory findings suggest a possible directional trend toward fewer and less prolonged symptoms in the intervention group, but do not provide statistically significant evidence that the nasal spray reduced respiratory symptoms in this per-protocol population.

### Among participants exposed to infected patients, respiratory symptom burden was lower with the nasal spray

Of the 67 control and 51 intervention participants who met the minimum adherence threshold, 39 (58%) and 34 (67%), respectively, reported exposure to a patient with a confirmed diagnosis of COVID-19, influenza, or RSV during the study period. Among these exposed participants, the risk of being symptomatic was 54% lower in the intervention group, though this was not statistically significant (RR = 0.46, 95% CI 0.16–1.30, p = 0.14; Figure 7A); odds of symptom incidence also trended lower in the intervention group but were not statistically significant (OR = 0.39, 95% CI 0.11-1.37, p = 0.14; Figure 7B). The intervention group experienced markedly fewer symptomatic episodes than the control group (4 vs. 14 episodes; Figure 7C). The incidence rate of symptomatic episodes was 67% lower in the intervention group (IRR = 0.33, 95% CI 0.11-0.99, p = 0.049; Figure 7D; Table 2). Symptom-day burden was 52% lower in the intervention group (SDBR = 0.48, 95% CI 0.28-0.81, p = 0.0083); Figure 7E; Table 2). Episode length did not differ significantly between groups in this subgroup (p = 0.8; Figure S3). Median LRT, URT, and systemic symptom scores did not differ significantly between exposed participants in the control and intervention groups (LRT p = 0.669; URT p = 0.719; systemic p = 0.824; Figure S4). Taken together, these findings suggest that use of the nasal spray may be associated with fewer respiratory symptom episodes and symptom-days after exposure to a patient with COVID-19, influenza, or RSV; however, these subgroup comparisons were exploratory and should be interpreted as hypothesis-generating rather than definitive.

**Figure 7.**
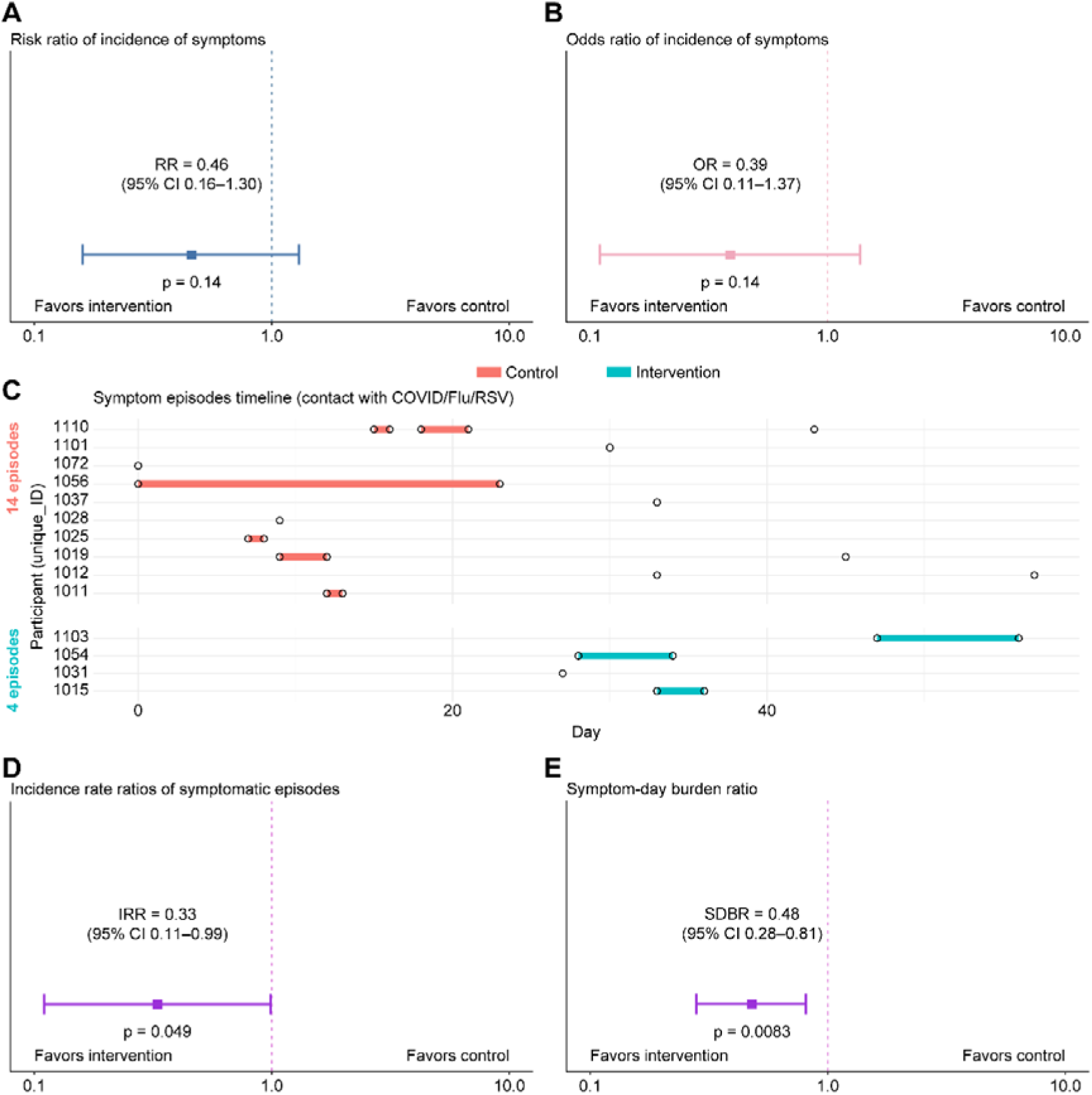
Respiratory symptom outcomes among participants reporting exposure to patients with confirmed COVID-19, influenza, or RSV (39 control, 34 intervention). **(A)** Risk ratio and **(B)** odds ratio of reporting symptoms. **(C)** Timing and duration of symptom episodes per participant (control, 14 episodes; intervention, 4 episodes); points denote single-day episodes. **(D)** Incidence rate ratio of symptomatic episodes, calculated as episodes per person-week in the intervention group relative to controls. **(E)** Symptom-day burden ratio, calculated as symptom-days per person-week in the intervention group relative to controls. In A, B, D, and E, squares show point estimates and lines show 95% CIs. Subgroup comparisons were exploratory and hypothesis-generating.

## Discussion

This prospective, randomized, exploratory study of frontline healthcare workers found that twice-daily use of the Profi nasal spray over eight weeks was feasible, generally acceptable, and well tolerated. Qualitative interviews complemented these quantitative findings, providing insight into participants’ experiences with daily use. Exploratory analyses showed numerically fewer respiratory symptoms among participants reporting exposure to patients with confirmed COVID-19, influenza, or RSV: the risk of becoming symptomatic (RR 0.46, 95% CI 0.16–1.30), the rate of symptomatic episodes (IRR 0.33, 95% CI 0.11–0.99), and overall symptom-day burden (SDBR 0.48, 95% CI 0.28–0.81) were each lower in the intervention group. These findings do not show that the Profi nasal spray prevented infection, but warrant further investigation in a larger, placebo-controlled clinical trial.

Preventive strategies require sustained adherence. Over half of participants (55%) used more than 50% of the expected spray amount (equivalent to roughly 7-14 applications per week if spread evenly), while an additional 30% used 20-50% (approximately 3-7 applications per week); however, bottle weights establish only estimated total use, not actual weekly dosing frequency. This level of use among frontline healthcare workers during a period of high community circulation of influenza, RSV, and COVID-19 supports the feasibility of regular Profi use in a demanding setting, and generalizability should be evaluated in broader populations. Qualitative interviews identified straightforward administration and easy integration into daily routines as facilitators, and forgetfulness and uncertainty about long-term use as barriers, suggesting that daily or seasonal dosing regimens, or adherence aids such as electronic reminders, could be explored in future studies. Because our adherence measure captured only cumulative spray use, future trials should assess dose-level adherence (e.g., daily diaries or electronic bottle monitoring) to distinguish consistent once-daily use from intermittent use. Product design characteristics, including spray mechanism and sensation after use, also emerged as factors that could influence long-term acceptability.

No serious adverse events were reported during the 8-week study period. Local effects such as nasal irritation, stinging or burning, and changes in smell or taste were infrequent across repeated survey assessments and did not show a clear relationship with adherence category, with isolated exceptions more consistent with individual variability than frequency of use. No participant discontinued use of the nasal spray due to an adverse event. Qualitative interviews similarly did not surface safety concerns, though some participants noted that local nasal effects could be a consideration for long-term continued use.

Drug-free nasal sprays are a promising class of interventions for respiratory virus and bacteria protection. *In vitro* and *in vivo* studies demonstrate that non-drug agents such as iota-carrageenan, the mucoadhesive polymer GCPQ, and P80 natural essence can inhibit viral entry and replication across SARS-CoV-2, influenza, and other respiratory pathogens. [23–26] Propolis-, carrageenan-, and hypertonic saline-based sprays can reduce upper respiratory symptom duration and viral clearance time in some trials [27–29].Our observations are broadly consistent with this evidence supporting non-pharmacologic nasal sprays as a feasible and safe method to potentially protect against respiratory infection.

Several studies in comparable healthcare settings provide context for the magnitude of our exploratory findings. A randomized double-blind, placebo-controlled trial of iota-carrageenan nasal spray in healthcare workers routinely exposed to patients with COVID-19 [12] differed from ours in several important respects. Participants were instructed to administer the spray four times daily for 21 days (compared with twice daily for 56 days in our study). The sample was also more than five times larger than our exposed subgroup (394 vs. 73). PCR-confirmed symptomatic infection was 79.8% lower with the spray (relative risk reduction, 95% CI 5.3–95.4; p = 0.03), corresponding to an absolute risk reduction of 4 percentage points. Among our exposed participants, the risk of reporting respiratory symptoms was 54% lower (RR 0.46**, 95% CI 0.16–1.30; p = 0.14**); unlike that trial, however, our outcome was self-reported, not lab-confirmed, and this difference was not statistically significant. However, symptom-day burden was 52% lower among our exposed intervention participants (SDBR 0.48, 95% CI 0.28–0.81; p = 0.0083). Our study employed continuous pre-exposure dosing, with variable and incompletely characterized exposure timing. Despite these methodological differences, the directionally similar findings support further investigation in a larger, placebo-controlled efficacy trial.

A symptom or exposure-triggered dosing regimen was evaluated in a larger randomized trial of UK primary care patients (13,799 randomized participants), in which a buffered-pH gel-based nasal spray was recommended for use at the first sign of illness, after potential exposure, or after prolonged close contact (up to six times daily), reducing total days of illness over six months by 18% relative to usual care (IRR 0.82, 99% CI 0.76-0.90) [30]. A similar 19% reduction was observed with saline spray (IRR 0.81, 99% CI 0.74–0.88). Neither significantly reduced the proportion of participants reporting respiratory illness. Because these estimates reflect a ratio of total illness-days rather than discrete symptomatic episodes, they are conceptually similar to what we term the symptom-day burden ratio (SDBR) elsewhere in this paper. Notably, only 25.6% of gel-spray participants with available adherence data reported using the spray after close contact with infected individuals, highlighting a potential challenge of exposure-triggered dosing. By comparison, among our exposed participants, use of Profi as a prescribed twice-daily regimen was associated with a 52% reduction in symptom-day burden (SDBR 0.48, 95% CI 0.28-0.81, p = 0.0083), although methodological differences between the studies preclude direct comparisons of efficacy. These comparisons are for context only; our study was designed and IRB-approved to assess safety and feasibility, and these symptom-based observations emerged from safety monitoring rather than a prespecified efficacy analysis, so they should not be read as evidence of a protective effect. Moreover, reactive use begins at or near the exposure itself, whereas continuous pre-exposure use must cover unpredictable exposure timing and typically requires much larger samples to detect an effect. Our exposed-subgroup analysis (n = 73) showed lower symptom-day burden despite the smaller sample and more demanding pre-exposure design, but it derives from a non-randomized comparison and should be interpreted as hypothesis-generating.

A phase 2 placebo-controlled trial tested azelastine, a pharmacologically active antihistamine spray, dosed three times daily for a mean of 56 days [31]. PCR-confirmed SARS-CoV-2 infection was 69% lower (OR 0.31, 95% CI 0.11-0.87), and PCR-confirmed infection with any respiratory virus was 58% lower (9.3% vs 22.0%). In our exploratory analysis, twice-daily Profi use was associated with a 54% lower risk and 61% lower odds of reporting respiratory symptoms among exposed participants, but these differences were not statistically significant and were based on self-reported symptoms rather than laboratory-confirmed infection. Unlike azelastine, which produced drug-related adverse effects, including bitter taste and nosebleeds, the tolerability issues observed with the Profi nasal spray were local and infrequent, with no serious adverse events, consistent with a non-pharmacologic, mechanical mode of action rather than systemic drug exposure.

Among participants who reported exposure to infected patients, we observed an unexpected pattern. Profi users had a numerically lower risk of developing symptoms, fewer symptomatic episodes, and fewer total days with symptoms. However, among those who developed symptoms, episode duration and severity did not differ significantly between groups. The lower symptom-day burden therefore appears to reflect fewer episodes rather than shorter or milder illness once symptoms began. This pattern is consistent with the spray’s proposed ability to trap and neutralize pathogens before they cause illness, but this interpretation remains speculative, as the study did not measure viral load or directly test the proposed mechanism.

This study has several strengths. The 8-week longitudinal follow-up with close monitoring of symptoms, safety, and spray use and tolerability provided a robust opportunity to assess feasibility and acceptability. Using bottle weight, rather than self-report alone, to estimate adherence and define the per-protocol subgroup is a further strength. Our mixed-methods design, combining the RiiQ with qualitative interviews, helped characterize participant experience, barriers to adherence, and perceived benefit. Conducting the study among frontline healthcare workers in a busy public hospital during peak respiratory virus season provided a real-world assessment of feasibility and safety.

We also acknowledge several limitations. The study was unblinded, and the control group did not receive a placebo spray, which could have affected symptom reporting. Respiratory symptoms were self-reported, without laboratory confirmation of infection, and the timing and intensity of reported exposures were not independently verified. Exclusions based on spray bottle weight and variable adherence reduced the sample size, particularly within the exposed, symptomatic subgroup, limiting statistical power and the precision of our estimates. Additionally, because adherence and reported exposure were assessed after randomization, restricting analyses to these subgroups may have introduced selection bias and reduced comparability between groups. The exploratory analyses involved multiple comparisons without adjustment, increasing the possibility of chance findings. Finally, the 8-week study duration was sufficient to assess short-term feasibility, safety, and acceptability but does not address longer-term tolerability or sustained adherence. Our findings should be validated in a larger, multicenter, placebo-controlled trial incorporating laboratory confirmation of respiratory infection and formally powered to assess efficacy.

## Conclusions

In conclusion, in this study we showed that the drug-free nasal spray Profi was feasible, generally acceptable, and well tolerated among frontline healthcare workers. Among those exposed to patients with respiratory infections, we also observed a promising but preliminary signal of symptom reduction that merits confirmation in a larger, adequately powered efficacy trial.

## Data Availability

The datasets supporting the conclusions of this article are included within the article and its supplementary files, in summary form. Individual-level data are available from the corresponding author on reasonable request.

## List of abbreviations

BRANY: Biomedical Research Alliance of New York
CI: confidence interval
FDA: Food and Drug Administration
GCPQ: palmitoyl-N-monomethyl-N,N-dimethyl-N,N,N-trimethyl-6-O-glycolchitosan
IRR: incidence rate ratio
IQR: interquartile range
LRT: lower respiratory tract
OR: odds ratio
PCANS: Pathogen Capture and Neutralizing Spray
RiiQ: Respiratory Infection Intensity and Impact Questionnaire
RR: risk ratio
RSV: respiratory syncytial virus
URT: upper respiratory tract

## Declarations

### Ethics approval and consent to participate

The trial protocol was approved by the Biomedical Research Alliance of New York Institutional Review Board (BRANY IRB File # 23-02-231-134). All study procedures were conducted in accordance with the ethical principles of the Declaration of Helsinki and applicable institutional and regulatory requirements. All participants provided written informed consent to participate in the study.

### Consent for publication

Not applicable.

### Authors’ contributions

V.M., H.N.O., and N.J. conceived and designed the study. M.K. and A.T. recruited participants. N.L. and T.O. randomized participants to the study groups and collected data. R.R. conducted the qualitative interviews. H.N.O. performed the statistical analysis, with contributions from N.J. H.N.O., V.M., and N.J. wrote the original draft of the manuscript. O.D. and J.M.K. provided high-level scientific guidance and, together with M.K., A.T., N.L., T.O., and R.R., reviewed and edited the final manuscript. J.N.L. provided critical feedback on the manuscript and edited it. All authors read and approved the submitted version.

## Acknowledgements

This work was supported by Flu Lab. Through grants and investments, Flu Lab supports efforts to advance innovative approaches for the prevention and treatment of influenza. We thank the frontline healthcare workers who participated in this study for their time during a demanding clinical period.

## References

1. Passioti M, Maggina P, Megremis S, Papadopoulos NG: The common cold: potential for future prevention or cure. Curr Allergy Asthma Rep 2014, 14(2):413.

2. About Common Cold [https://www.cdc.gov/common-cold/about/index.html]

3. Molinari NA, Ortega-Sanchez IR, Messonnier ML, Thompson WW, Wortley PM, Weintraub E, Bridges CB: The annual impact of seasonal influenza in the US: measuring disease burden and costs. Vaccine 2007, 25(27):5086–5096.

4. Hanage WP, Schaffner W: Burden of Acute Respiratory Infections Caused by Influenza Virus, Respiratory Syncytial Virus, and SARS-CoV-2 with Consideration of Older Adults: A Narrative Review. Infect Dis Ther 2025, 14(Suppl 1):5–37.

5. Larsen PS, Heebøll J, Meyer KE: Measured Air Flow Leakage in Facemask Usage. Int J Environ Res Public Health 2023, 20(3).

6. Sungnak W, Huang N, Bécavin C, Berg M, Queen R, Litvinukova M, Talavera-López C, Maatz H, Reichart D, Sampaziotis F et al: SARS-CoV-2 entry factors are highly expressed in nasal epithelial cells together with innate immune genes. Nature Medicine 2020, 26(5):681–687.

7. Hou YJ, Okuda K, Edwards CE, Martinez DR, Asakura T, Dinnon KH, 3rd, Kato T, Lee RE, Yount BL, Mascenik TM et al: SARS-CoV-2 Reverse Genetics Reveals a Variable Infection Gradient in the Respiratory Tract. Cell 2020, 182(2):429–446.e414.

8. Wang CC, Prather KA, Sznitman J, Jimenez JL, Lakdawala SS, Tufekci Z, Marr LC: Airborne transmission of respiratory viruses. Science 2021, 373(6558):eabd9149.

9. Ivanova N, Sotirova Y, Gavrailov G, Nikolova K, Andonova V: Advances in the Prophylaxis of Respiratory Infections by the Nasal and the Oromucosal Route: Relevance to the Fight with the SARS-CoV-2 Pandemic. Pharmaceutics 2022, 14(3):530.

10. Williamson S, Dennison L, Greenwell K, Denison-Day J, Mowbray F, Richards-Hall S, Smith D, Bradbury K, Ainsworth B, Little P et al: Using nasal sprays to prevent respiratory tract infections: a qualitative study of online consumer reviews and primary care patient interviews. BMJ Open 2022, 12(6):e059661.

11. Winchester S, John S, Jabbar K, John I: Clinical efficacy of nitric oxide nasal spray (NONS) for the treatment of mild COVID-19 infection. Journal of Infection 2021, 83(2):237–279.

12. Figueroa JM, Lombardo ME, Dogliotti A, Flynn LP, Giugliano R, Simonelli G, Valentini R, Ramos A, Romano P, Marcote M et al: Efficacy of a Nasal Spray Containing Iota-Carrageenan in the Postexposure Prophylaxis of COVID-19 in Hospital Personnel Dedicated to Patients Care with COVID-19 Disease. International Journal of General Medicine 2021, 14:6277–6286.

13. Almanza-Reyes H, Moreno S, Plascencia-López I, Alvarado-Vera M, Patrón-Romero L, Borrego B, Reyes-Escamilla A, Valencia-Manzo D, Brun A, Pestryakov A et al: Evaluation of silver nanoparticles for the prevention of SARS-CoV-2 infection in health workers: In vitro and in vivo. PLOS ONE 2021, 16(8):e0256401.

14. Joseph J, Baby HM, Quintero JR, Kenney D, Mebratu YA, Bhatia E, Shah P, Swain K, Lee D, Kaur S et al: Toward a Radically Simple Multi-Modal Nasal Spray for Preventing Respiratory Infections. Advanced Materials 2024, 36(46):2406348.

15. 2024-2025 Respiratory Disease Season Outlook Evaluation

16. Osborne RH, Norquist JM, Elsworth GR, Busija L, Mehta V, Herring T, Gupta SB: Development and validation of the Influenza Intensity and Impact Questionnaire (FluiiQ™). Value Health 2011, 14(5):687–699.

17. Osborne RH, Nelson LM, Fehnel S, Williams N, Bender RH, Ziemiecki R, Gymnopoulou E, De Paepe E, Vandendijck Y, Norcross L et al: Evaluation of symptoms in respiratory syncytial virus infection in adults: psychometric evaluation of the Respiratory Infection Intensity and Impact Questionnaire™ symptom scores. J Patient Rep Outcomes 2023, 7(1):51.

18. Stjärne P, Mösges R, Jorissen M, Passàli D, Bellussi L, Staudinger H, Danzig M: A randomized controlled trial of mometasone furoate nasal spray for the treatment of nasal polyposis. Arch Otolaryngol Head Neck Surg 2006, 132(2):179–185.

19. Osterberg L, Blaschke T: Adherence to medication. N Engl J Med 2005, 353(5):487–497.

20. Baumgartner PC, Haynes RB, Hersberger KE, Arnet I: A Systematic Review of Medication Adherence Thresholds Dependent of Clinical Outcomes. Front Pharmacol 2018, 9:1290.

21. Stockwell MS, Reed C, Vargas CY, Wang L, Alba LR, Jia H, LaRussa P, Larson EL, Saiman L: Five-Year Community Surveillance Study for Acute Respiratory Infections Using Text Messaging: Findings From the MoSAIC Study. Clin Infect Dis 2022, 75(6):987–995.

22. Byington CL, Ampofo K, Stockmann C, Adler FR, Herbener A, Miller T, Sheng X, Blaschke AJ, Crisp R, Pavia AT: Community Surveillance of Respiratory Viruses Among Families in the Utah Better Identification of Germs-Longitudinal Viral Epidemiology (BIG-LoVE) Study. Clin Infect Dis 2015, 61(8):1217–1224.

23. Morokutti-Kurz M, Fröba M, Graf P, Große M, Grassauer A, Auth J, Schubert U, Prieschl-Grassauer E: Iota-carrageenan neutralizes SARS-CoV-2 and inhibits viral replication in vitro. PLOS ONE 2021, 16(2):e0237480.

24. Pyrć K, Milewska A, Duran EB, Botwina P, Dabrowska A, Jedrysik M, Benedyk M, Lopes R, Arenas-Pinto A, Badr M et al: SARS-CoV-2 inhibition using a mucoadhesive, amphiphilic chitosan that may serve as an anti-viral nasal spray. Scientific Reports 2021, 11(1):20012.

25. Fais F, Juskeviciene R, Francardo V, Mateos S, Guyard M, Viollet C, Constant S, Borelli M, Hohenfeld IP: Drug-Free Nasal Spray as a Barrier against SARS-CoV-2 and Its Delta Variant: In Vitro Study of Safety and Efficacy in Human Nasal Airway Epithelia. International Journal of Molecular Sciences 2022, 23(7):4062.

26. Zaderer V, Diem G, Posch W, Jakschitz T, Bonn GK, Bellmann-Weiler R, Huber LA, Wilflingseder D: P80 natural essence spray and lozenges provide respiratory protection against Influenza A, B, and SARS-CoV-2. Respiratory Research 2024, 25(1):102.

27. Esposito C, Garzarella EU, Bocchino B, D’Avino M, Caruso G, Buonomo AR, Sacchi R, Galeotti F, Tenore GC, Zaccaria V et al: A standardized polyphenol mixture extracted from poplar-type propolis for remission of symptoms of uncomplicated upper respiratory tract infection (URTI): A monocentric, randomized, double-blind, placebo-controlled clinical trial. Phytomedicine 2021, 80:153368.

28. Halley C, Honeywill C, Kang J, Pierse N, Robertson O, Rawlinson W, Stelzer-Braid S, Willink R, Crane J: Preventing Upper Respiratory Tract Infections With Prophylactic Nasal Carrageenan: A Feasibility Study. Future Microbiology 2023, 18(18):1319–1328.

29. Cegolon L, Mastrangelo G, Emanuelli E, Camerotto R, Spinato G, Frezza D: Early Negativization of SARS-CoV-2 Infection by Nasal Spray of Seawater plus Additives: The RENAISSANCE Open-Label Controlled Clinical Trial. Pharmaceutics 2022, 14(11):2502.

30. Little P, Vennik J, Rumsby K, Stuart B, Becque T, Moore M, Francis N, Hay AD, Verheij T, Bradbury K et al: Nasal sprays and behavioural interventions compared with usual care for acute respiratory illness in primary care: a randomised, controlled, open-label, parallel-group trial. Lancet Respir Med 2024, 12(8):619–632.

31. Lehr T, Meiser P, Selzer D, Rixecker T, Holzer F, Mösges R, Smola S, Bals R: Azelastine Nasal Spray for Prevention of SARS-CoV-2 Infections: A Phase 2 Randomized Clinical Trial. JAMA Intern Med 2025, 185(11):1309–1317.

