## Supplementary Materials for "Feasibility, Acceptability, and Safety of a Drug-Free Nasal Spray in Frontline Healthcare Workers During Respiratory Virus Season: A Randomized Pilot Study"

**Corresponding author:**

*Correspondence: Vidya Menon, NYC Health and Hospitals/Lincoln, Bronx, NY, USA 10451. Email: [menonv@nychhc.org](mailto:menonv@nychhc.org)

**Supplementary figures**

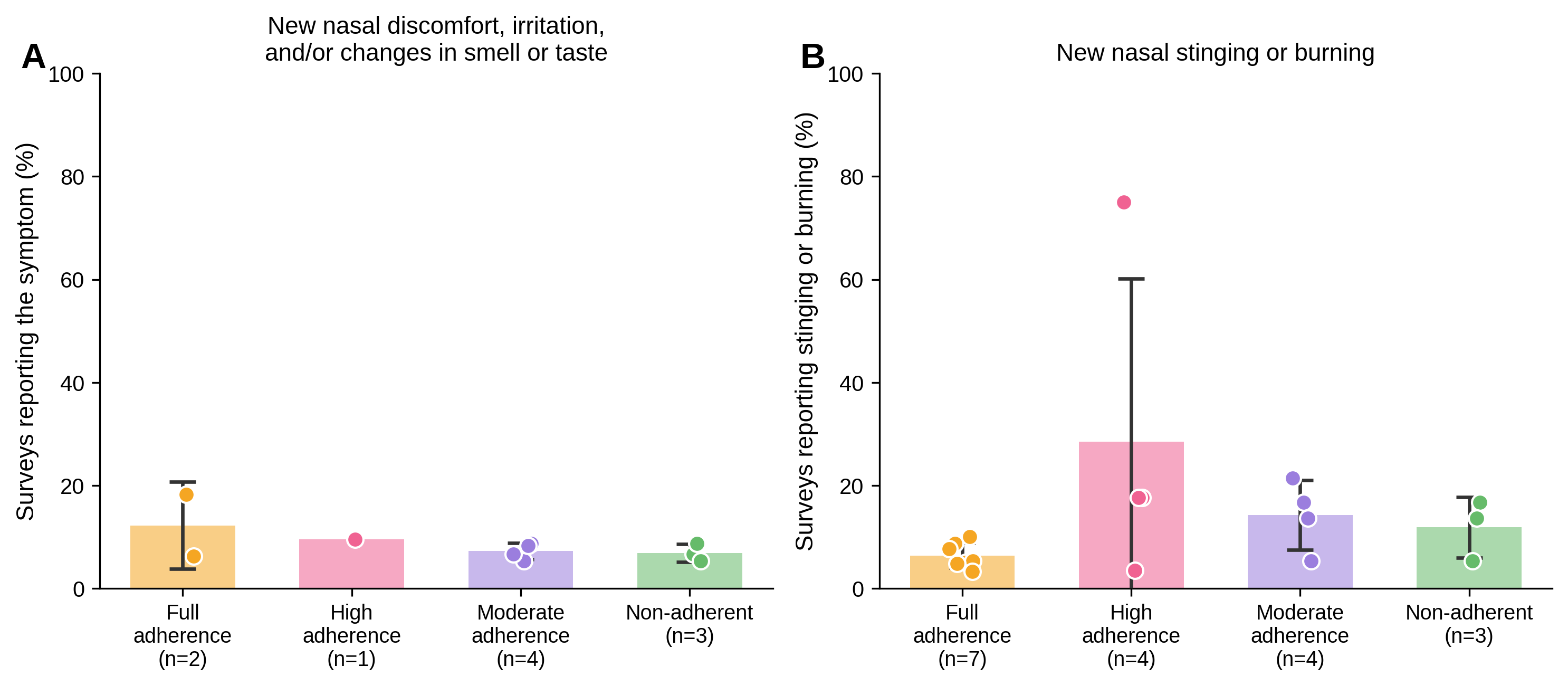

**Figure S1.** Local symptom frequency per participant. Percentage of each participant's surveys reporting the event, by adherence category, for **(A)** new nasal discomfort, irritation, and/or changes in smell or taste, and **(B)** new nasal stinging or burning. Bars show mean ± SD; n under each axis gives the number of participants reporting the event in that category. In B, the high-adherence outlier reported stinging or burning in 75% of surveys.

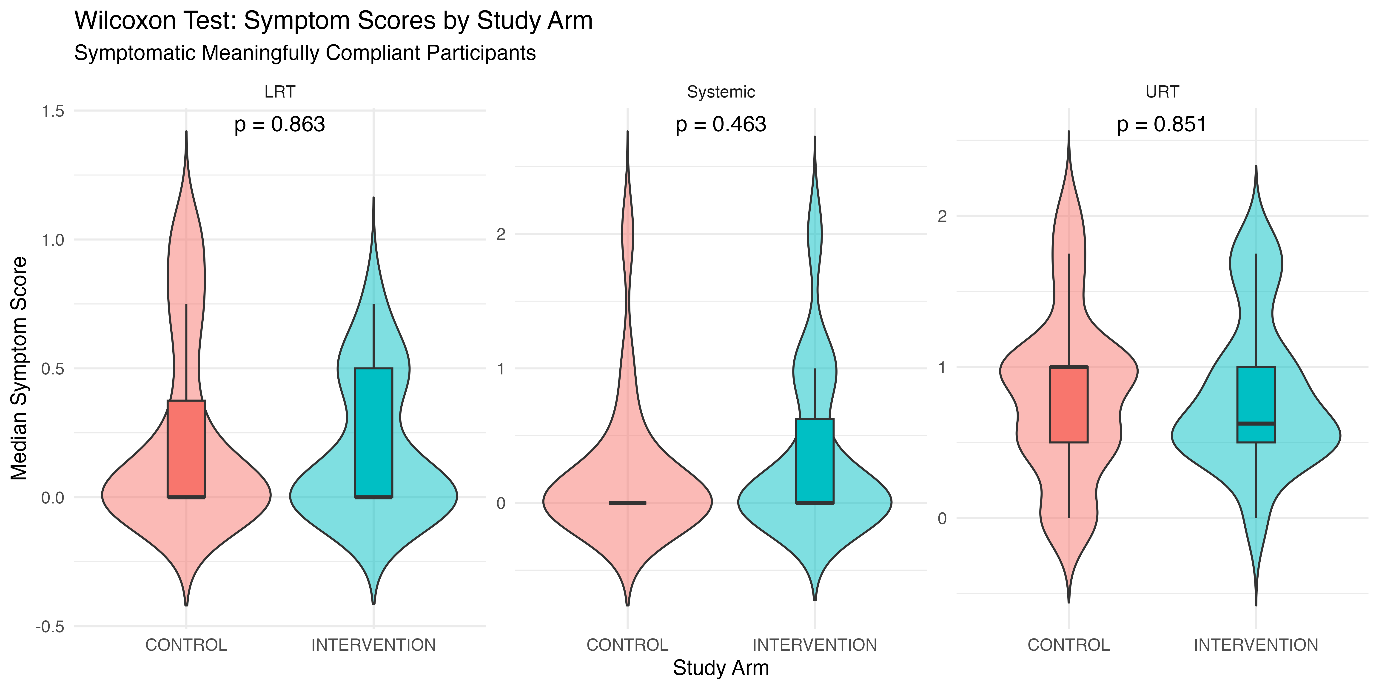

**Figure S2.** Violin plots showing LRT, URT, Systemic Symptom Scores (Control vs. Meaningfully Compliant Participants).

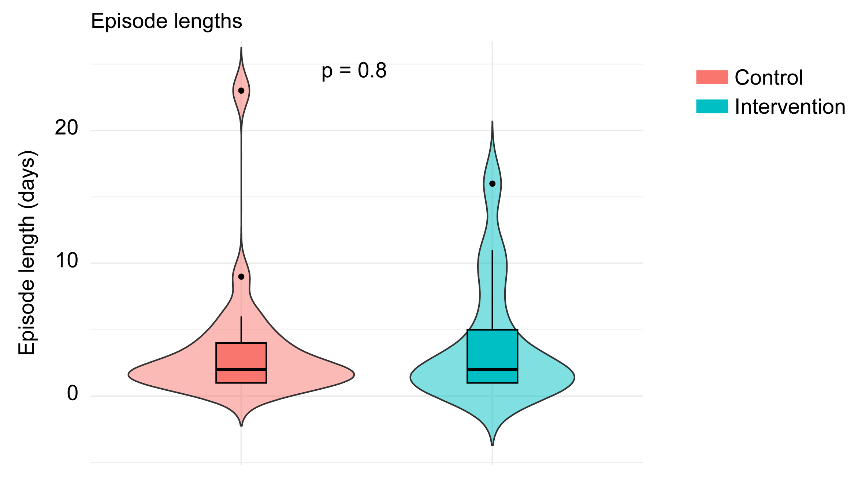

**Figure S3.** Median RiiQ symptom domain scores among symptomatic participants. Lower respiratory tract (LRT), systemic, and upper respiratory tract (URT) symptom scores for symptomatic controls versus symptomatic intervention participants who met the minimum adherence threshold. Groups compared using the Wilcoxon rank-sum test.

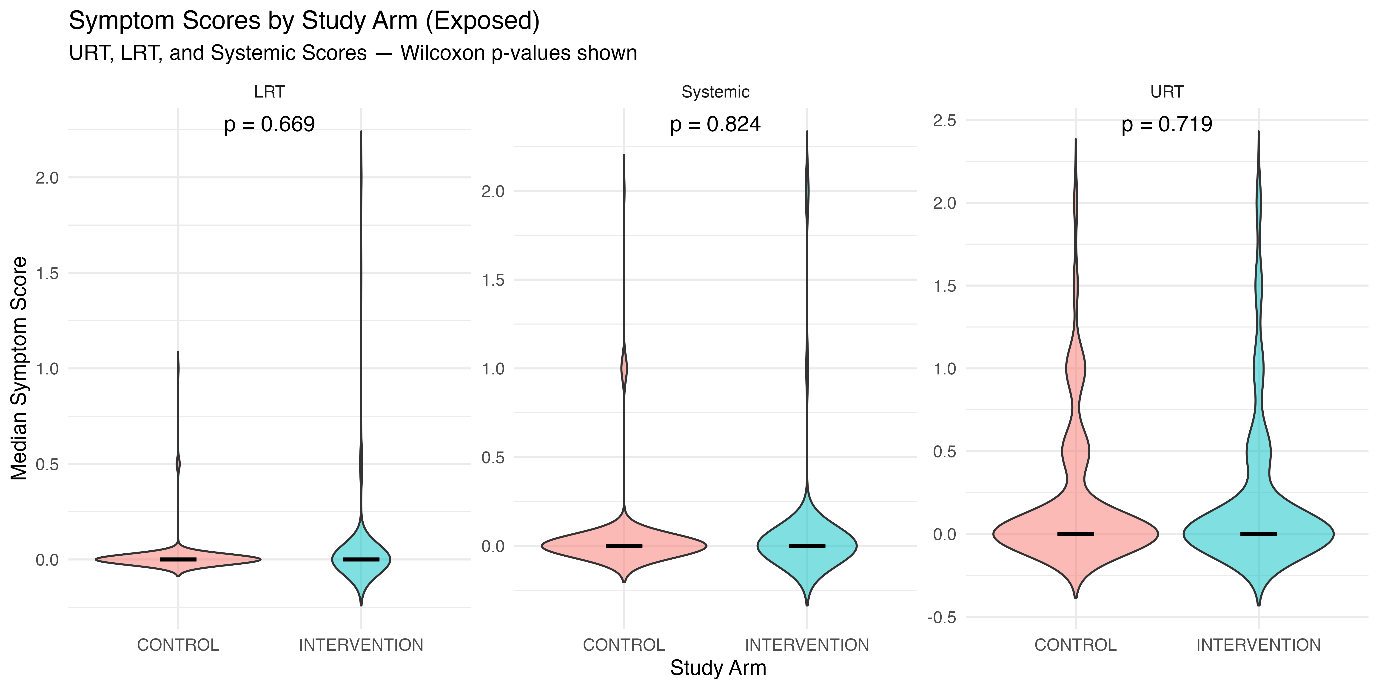

**Figure S4.** Median RiiQ symptom domain scores among exposed participants. Lower respiratory tract (LRT), systemic, and upper respiratory tract (URT) symptom scores for exposed controls versus exposed intervention participants who met the minimum adherence threshold. Groups compared using the Wilcoxon rank-sum test.

**Supplementary tables**

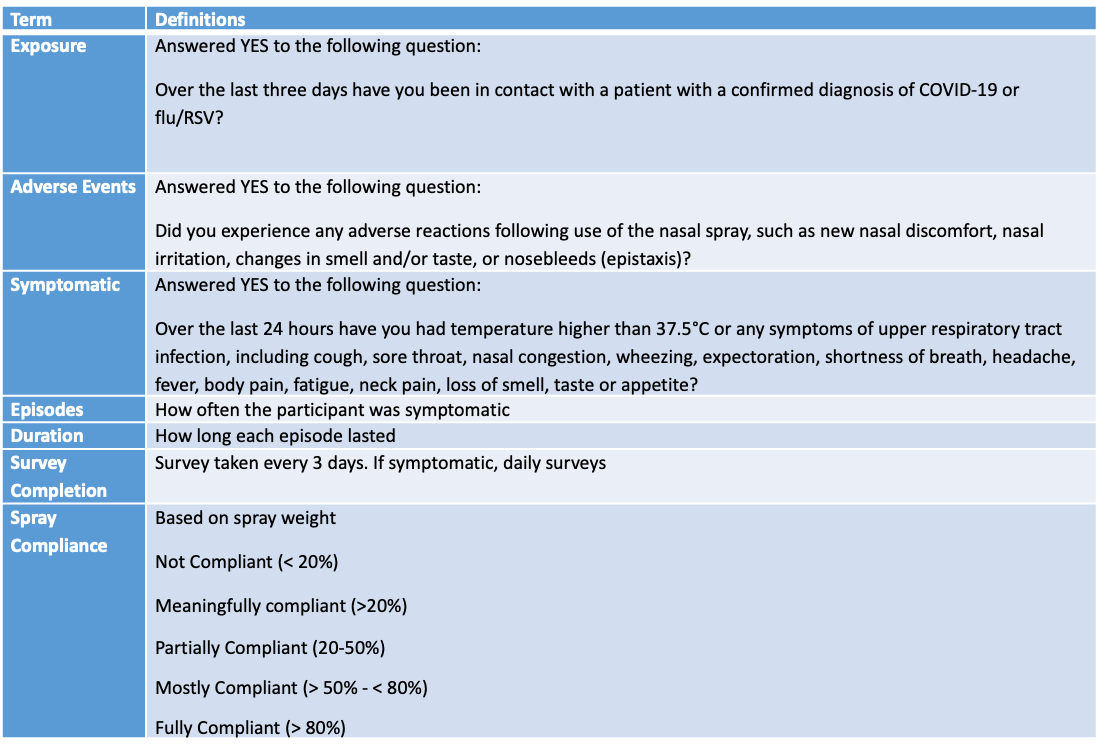
**Table S1:** Definitions of key study terms.

**Table S2:** Top 3 most common individual symptoms by study arm. Values reflect the number and percentage of symptom-survey responses (not participants) in which each symptom was reported, out of 979 total survey responses in the intervention group and 1,107 in the control group.

| **Intervention** | **Control** |
| --- | --- |
| Nasal congestion: 56/979 (5.7%) | Nasal congestion: 66/1107 (6%) |
| Fatigue: 53/979 (5.4%) | Cough: 42/1107 (3.8%) |
| Sore throat: 45/979 (4.6%) | Expectoration: 39/1107 (3.5%) |

**Questionnaire I**

1) Have you received Flu, COVID and/or RSV vaccinations in the last year prior to enrollment?

- Yes
- No

2) Did you spray the formulation twice in the last 24 hours?

- Yes
- No
- NA

3) Was the spray easy to use?

- Yes
- No
- NA

4) Was the scent of the spray acceptable

- Yes
- No
- NA

5) Did it sting or burn?

- Yes
- No
- NA

6) Did you experience any adverse reactions following use of the nasal spray, such as new nasal discomfort, nasal irritation, changes in smell and/or taste, or nosebleeds (epistaxis)?

- Yes
- No
- NA

7) Over the last three days have you been in contact with a patient with a confirmed diagnosis of COVID-19 or flu/RSV?

- Yes
- No

8) Over the last 24 hours have you had temperature higher than 37.5°C or any symptoms of upper respiratory tract infection, including cough, sore throat, nasal congestion, wheezing, expectoration, shortness of breath, headache, fever, body pain, fatigue, neck pain, loss of smell, taste or appetite?

- Yes
- No
